# The prevalence of Tuberous sclerosis deduced from disease-causing *TSC1* and *TSC2* variants in the general population

**DOI:** 10.64898/2026.11.26.26369110

**Authors:** Santosh Varughese, Mary Huang, Judy Savige

## Abstract

Tuberous sclerosis is caused by pathogenic *TSC1* and *TSC2* variants and characterised by widespread tissue hamartoma, and, in severe cases, intellectual disability and seizures. A previous survey suggested a population frequency of one in 5,800 but only included people with diagnosed disease. This study calculated the population frequency of tuberous sclerosis from disease-causing variants assessed computationally or from variant databases. Population frequencies were estimated from disease-causing *TSC1* and *TSC2* variants in the gnomAD v.2.1.1 or v.4.1 databases from: the sum of structural and copy number changes; null variants; and rare missense changes that were damaging computationally; or from the number of gnomAD variants that were classified disease-causing in the LOVD, ClinVar or HGMD databases.

We expected a population frequency more common than one in 5,800 but the results varied with different strategies. We decided that the most likely population frequency included the number of rare variants (≤5) in gnomADv.2.1.1 that were disease-causing in the LOVD *TSC1* and *TSC2* databases which are curated by gene experts. This resulted in a population frequency of one in 3,720 (one in 13,226 for *TSC1*, and one in 5,120 for *TSC2*), which are still underestimates because LOVD does not include assessments for each gnomAD change. Disease-causing variants were mainly missense changes that are typically associated with milder disease which explains why they are found in a normal population. In conclusion, Tuberous sclerosis is more common in the general population than estimated previously, probably due to missense changes that suggest undiagnosed milder disease.

## Introduction

Tuberous sclerosis is characterised clinically by widespread tissue hamartoma and, sometimes, intellectual disability and seizures [1–3]. It results from pathogenic variants in the *TSC1* or *TSC2* tumour suppressor genes [4] **(Table 1)**, that produce overactivation of the mammalian target of rapamycin (mTOR) pathway and the clinical phenotypes.

**Table 1:** Genes, mechanisms, clinical features in Tuberous sclerosis.

| **Gene** | **Gene and protein features** | **Disease mechanism** | **Clinical features** |
|---|---|---|---|
| *TSC1* Tuberous Sclerosis Complex Subunit 1 (MIM: 191100), AD | 1164 amino acids, all types of pathogenic variants located throughout the gene and found in ClinVar | A tumour suppressor gene encoding hamartin. Hamartin binds to and stabilizes the GTPase-activating protein tuberin. The resulting complex negatively regulates the mammalian target of rapamycin complex 1 (mTORC1) signalling which is a regulator of cell growth | Variable phenotype, with intellectual disability, seizures, hamartoma in tumours in multiple organs, including the brain, heart, skin, eyes, kidney, lung and liver; angiolipoma in the kidney, FSGS, kidney cysts, impaired kidney function; lung lymphangio-leiomyomatosis |
| *TSC2* Tuberous Sclerosis Complex Subunit 2 (MIM:191092), AD | 1807 amino acids, all types of pathogenic variants located throughout the gene and found in ClinVar | Catalytic component of the Tuberous Sclerosis complex, a multiprotein complex that acts as a negative regulator of the canonical mTORC1 complex, an evolutionarily conserved central nutrient sensor that stimulates anabolic reactions and macromolecule biosynthesis to promote cellular growth |  |

Kidney disease is the second commonest cause of death in adults with tuberous sclerosis [5]. Kidney abnormalities include angiomyolipoma, cysts, kidney failure and less frequently, focal and segmental glomerulosclerosis and cancer [6].

Angiomyolipoma are benign tumours of vascular tissue, smooth muscle, and fat [7] that occur especially in women, older people, and *TSC2* deletions [8] or biallelic variants [9]. Multiple bilateral angiomyolipoma result in tissue destruction, secondary focal and segmental glomerulosclerosis, and impaired kidney function.[10]

Solitary or multiple small kidney cysts are present in half of those affected with tuberous sclerosis [11] probably from the effect of the mTOR pathway on cystogenesis. Cysts are more common in men, with increasing age,[11] and, again, with *TSC2* variants.[12] Proteinuria and chronic kidney disease that progresses to kidney failure can occur even without angiomyolipoma or kidney cysts.

About 2% of people with tuberous sclerosis have deletions involving *TSC2* and the adjacent *PKD1* gene [13] resulting in the ‘*TSC2*/*PKD1* contiguous gene’ syndrome, with early onset disease, kidney cysts resembling Autosomal Dominant Polycystic Kidney Disease [14], kidney failure and an increased risk of multifocal renal cell carcinoma.

The diagnosis of Tuberous sclerosis is suspected clinically and confirmed with genetic testing. Ninety % of people affected have a disease-causing variant demonstrated with a targeted gene panel. Most have a heterozygous pathogenic change, which often occurs *de novo*, and mosaicism may be present. Disease-causing *TSC1* variants are reported to be mainly null [15, 16], and *TSC2* variants include both null and missense changes **(Figure 1)**[16]. *TSC1* variants account for about one third of those detected.

**Figure 1:**
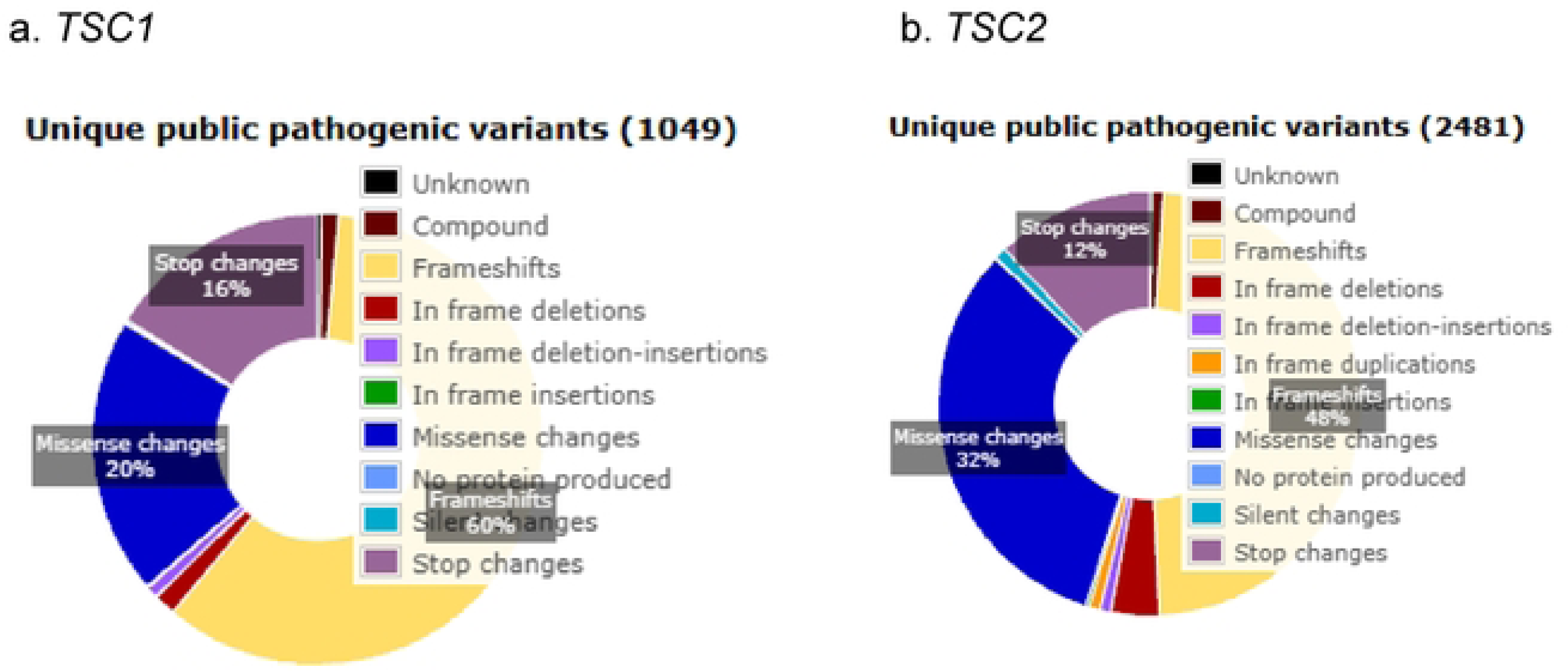
Types of pathogenic and likely pathogenic variants in *TSC1* and *TSC2* in the LOVD datasets (https://www.lovd.nl/). These demonstrate that reported *TSC1* variants in LOVD include frameshifts (60%), missense changes (20% and stop changes (16%). *TSC2* variants include frameshifts (48%), missense changes (32%) and stop changes (12%). All percentages are approximate.

*TSC2* variants are typically associated with more severe clinical features with an increased risk of intellectual disability, cardiac rhabdomyoma, facial angiofibroma, pulmonary lymphangioleiomyomatosis and kidney abnormalities, [17, 18]. In general, null variants result in more severe disease than missense changes but the phenotype, severity and age at diagnosis vary even within a family with the same variant.[19] Penetrance is considered complete but the phenotype may be subtle.[15]

The population frequency of tuberous sclerosis is not known with certainty. Questionnaires completed by caregivers suggest that it affects at least one in 18,000 [20] and a survey of patients and their parents found a frequency of one in 5,800 [21]. However these are likely underestimates since they only included people who were already diagnosed. A computational study found a frequency of one in 2,315 from the number of truncating pathogenic variants in the gnomAD normal population database.[22] While sporadic isolated angiomyolipomas are present in 0.13% of the population by ultrasonography [23] and 2.2% by CT scan [24], these are commonly associated with somatic rather than germline *TSC2* variants. No other gene has been implicated in sporadic disease.[8] More accurate estimates of the population frequency will help improve clinician awareness of this disease and health service planning, as well as encourage pharmaceutical companies to develop further targeted therapies.

We suspected that the population frequency was more common than one in 5,800. The present study compared the population frequencies of tuberous sclerosis calculated from predicted pathogenic *TSC1* and *TSC2* variants in gnomAD derived computationally or from databases of disease-causing variants. The computational strategy is similar to the ones used previously for AD polycystic kidney disease, Alport syndrome, Gitelman syndrome, Menkes disease, and various mucopolysaccharidoses.[22, 25–28] This method is appropriate where disease results from null and missense variants and a loss of function mechanism. Each of the tools and datasets used here has strengths and limitations. gnomAD itself is large and accessible, but includes no clinical data. The Leiden Open Variation Database (LOVD) is curated by gene experts. However LOVD, Human Gene Mutation Database (HGMD) and ClinVar do not include assessments for each gnomAD variant. In addition, LOVD and HGMD were established before the publication of the American College of Medical Genetics/Association of Molecular Pathologists (ACMG/AMP) criteria [29] and the availability of datasets that established rarity.

## Methods

### Population databases

This method has been reported previously [30, 31] and is described here briefly. The population frequencies were calculated from genomic data in the gnomAD databases v.2.1.1 and v.4.1, where 19% of the variants found in v.4.1 are also present in v.2.1.1.

gnomADv.2.1.1 comprises 141,456 samples that have undergone Whole Exome Sequencing (WES) or 10,847 Whole Genome Sequencing (WGS). More than half (80,000, 57%) are from participants recruited for clinical trials in diabetes, cardiac or neuropsychiatric disease, or from their matched controls. Results for structural but not copy number variants are available for some samples (n=10,847).

A control group from the gnomAD v.2.1.1 cohort (n=60,146) was also examined. This included age and sex-matched controls for participants in the clinical trials. Here they were examined separately to ensure that there was no bias from the inclusion of people with a neuropsychiatric disease in the overall outcome.

gnomAD4.1 comprises 807,162 samples from mainly normal adults who have undergone WES, but for whom there is also data for structural (n=63,046) and copy number (n=464,297) variants.

Both gnomADv.2.1.1 and gnomADv.4.1 include equal numbers of male and female adults, and people of diverse ancestries but they do not include clinical data so that the ACMG/AMP criteria cannot be used to assess pathogenicity.

Institutional review board approval was not required for this study since all participants had consented at recruitment to the ongoing use of their anonymized demographic and genomic data.

Variants were downloaded in February to July 2025, and reviewed in February-June 2026.

### Population frequency for tuberous sclerosis using our strategy and gnomAD v.2.1.1

The population frequency for Tuberous sclerosis was calculated from the population frequencies for predicted pathogenic variants in *TSC1* and *TSC2*.

In both *TSC1* and *TSC2*, Simple ClinVar demonstrated that both null and missense pathogenic variants occurred throughout *TSC1* and *TSC2* (**Figure 2**, Simple ClinVar 19, https://simple-clinvar.broadinstitute.org/).

**Figure 2:**
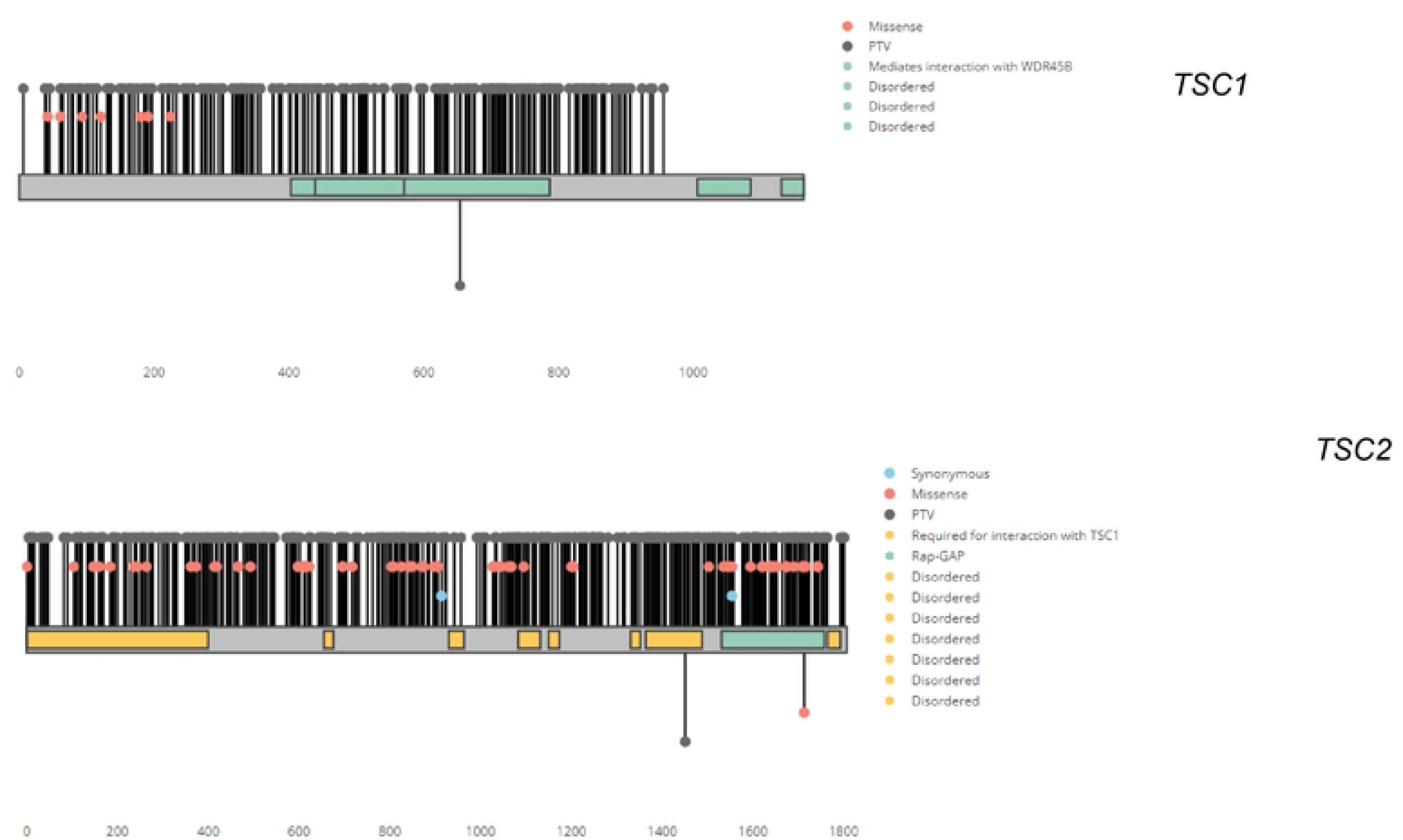
Pathogenic and likely pathogenic variants in *TSC1* and *TSC2* from Simple ClinVar (https://simple-clinvar.lalresearchgroup.org/).

### Filtering strategy

Variants in *TSC1* and *TSC2* were downloaded, and annotated using ANNOVAR (https://annovar.openbioinformatics.org/). Intronic, 5’ and 3’ UTR, and synonymous changes were excluded, and the remaining variants were assessed for pathogenicity using the following protocol [32] **(Figure 3).** All structural and copy number variants that affected an exon and null changes were ‘predicted pathogenic’ no matter how often they were found in gnomAD. Missense variants, though, were required to be rare, classified as disease-causing in all the computational tools used and affecting a conserved amino acid.

**Figure 3:**
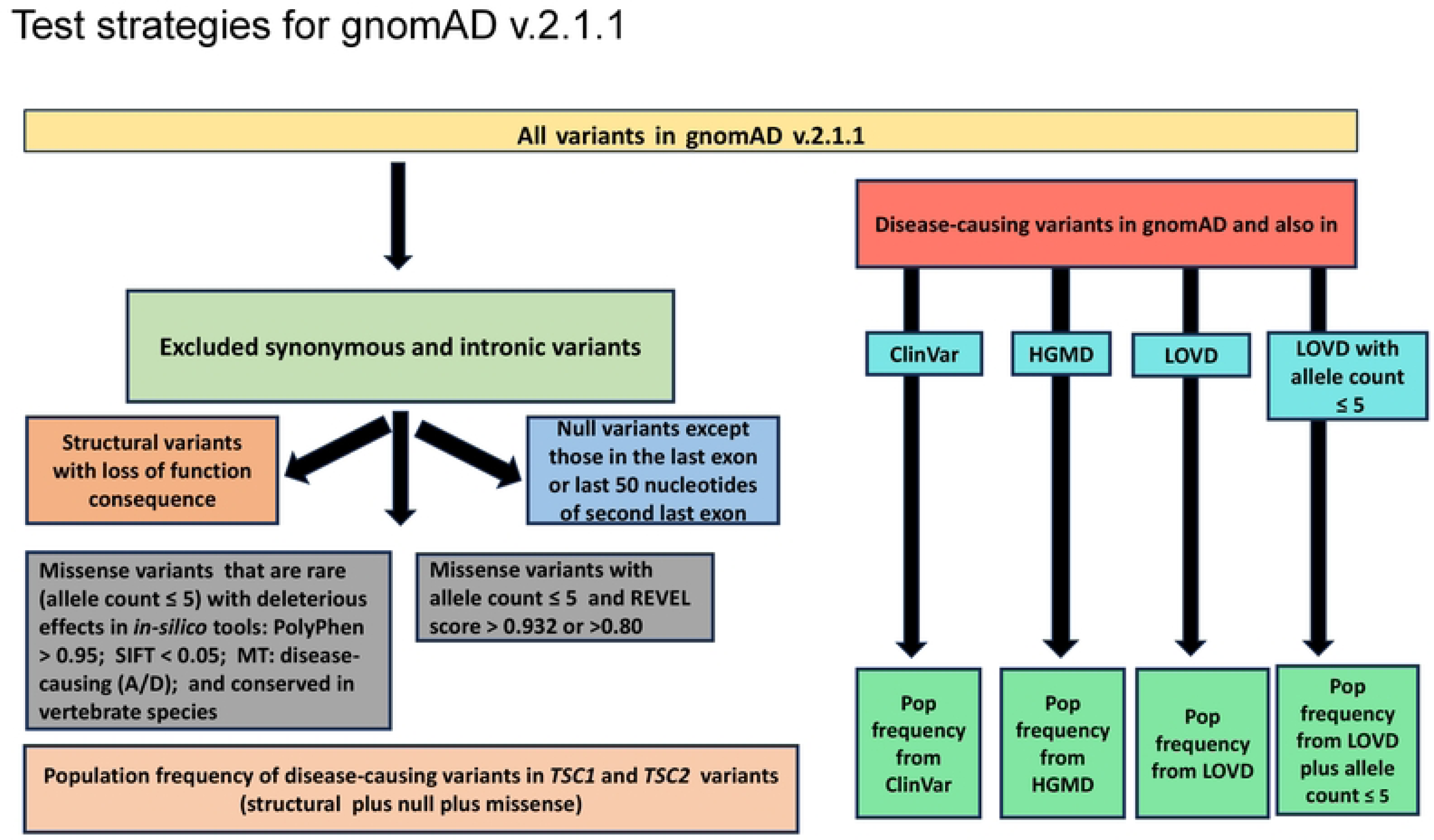
Filtering strategies tested for identifying predicted pathogenic variants in gnomAD v.2.1.1. The final strategy was to count gnomAD variants that were rare (≤ 5) and assessed as disease-causing in LOVD. The population frequency was also calculated from gnomAD v.4.1 using disease-causing variants found in LOVD with an allele frequency ≤ 30 or ≤ 5 in gnomAD v.4.1.

#### Structural variants

Structural variants were available for both gnomAD v.2.1.1 and v.4.1 and those that were classified as Loss of Function and that affected an exon were assessed as predicted pathogenic. The number of people in this subgroup of patients was corrected to be equivalent to the number examined elsewhere for the whole cohort.

#### Copy number variants

Copy number variants were only available for gnomAD v.4.1 and those that resulted in the loss of at least one exon were predicted pathogenic, and again the number in this subgroup was corrected for to be equivalent to the whole cohort.

#### Null variants

Null variants (frameshift, terminating and canonical splice variants), except those affecting the last exon and the last 50 nucleotides of the penultimate exon, which do not undergo nonsense-mediated decay,[33] were assessed as predicted pathogenic, regardless of their allele counts. The locations for the final nucleotides to be included were obtained from Alamut (https://www.sphiagenetics.com).

#### Missense variants

Missense variants were predicted pathogenic if they were rare (≤5 in gnomAD v.2.1.1) and disease-causing in all of: PP2 (Polymorphism Phenotyping v2, PolyPhen-2) score ≥ 0.95 (http://genetics.bwh.harvard.edu/pph2/); SIFT4G (Sorting Intolerant From Tolerant) score ≤ 0.05; and “disease causing or probably deleterious” (D) or “disease-causing automatic and known to be deleterious” (A) in Mutation Taster (MT)(https://www.mutationtaster.org/info/documentation.html). These variants were also examined for conservation of the affected amino acid, that is, the amino acid was the same (*) or similar (:) in three vertebrate species (chicken, mice, humans), using the Ensembl reference sequences (http://asia.ensembl.org/index.html) and Clustal Omega (https://www.ebi.ac.uk/Tools/).

Our assessments for pathogenicity were evaluated in two ways. Twenty benign or likely benign and 20 pathogenic or likely pathogenic missense variants were selected from LOVD, and assessed using our strategy.

In addition, we used REVEL scores >0.932 which has strong evidence [34] or > 0.80 which has good discriminating ability [35] as an alternative to our method for assessing missense changes [36]. REVEL scores incorporate 13 different *in silico* tools including PP2, SIFT and Mutation taster as well as some for conservation.

### Calculation of the population frequencies of Tuberous sclerosis

The total number of people with a predicted pathogenic variant was divided by the mean number of people who had undergone sequencing for *TSC1* or *TSC2* in gnomAD, assuming that each person had inherited only one variant for *TSC1* or *TSC2*.

### Population frequencies of tuberous sclerosis using different pathogenic variant databases

The population frequencies for tuberous sclerosis were also calculated from variants found in gnomAD and assessed as disease-causing in ClinVar (https://www.ncbi.nlm.nih.gov/clinvar/), LOVD (https://databases.lovd.nl/shared/genes), or HGMD (https://www.hgmd.cf.ac.uk/ac/index.php). Variants were included regardless of how often they were found in gnomAD since these assessments were typically made by accredited testing laboratories and, more recently, based on the ACMG/AMP criteria and rarity as defined by large datasets. For ClinVar, variants were also included in our assessment if they were assessed as ‘Conflicting’ with assessments of a Variant of Uncertain Significance and a Pathogenic or Likely pathogenic (but not Benign or Likely benign) variant.

### Reassessment of the population frequency using variants assessed disease-causing in LOVD and with an allele frequency ≤ 5 in gnomAD v.2.1.1

Preliminary studies demonstrated a wide variation between the results from our strategy, and using LOVD, ClinVar and HGMD. We then investigated the results for gnomAD v.2.1.1 and gnomAD v.4.1 using all disease-causing variants in LOVD, all disease-causing variants in ClinVar, variants disease-causing in both LOVD and ClinVar and disease-causing variants in LOVD that were rare (≤5 in gnomAD v.2.1.1 or v.4.1). LOVD was chosen for the final assessments because the databases for *TSC1* and *TSC2* are curated by gene experts.

### Statistical Analysis

The results were compared using Graphpad (https://www.graphpad.com/) and with chi-squared calculations with Yates’ correction.

## Results

### Population frequency of tuberous sclerosis in gnomAD v.2.1.1 Population frequency using our strategy for the overall cohort

In the overall cohort, predicted pathogenic variants were found in 361 people corresponding to a population frequency of one in 330 in gnomAD. These comprised no structural variants, 27 null variants in 98 people, and 168 predicted pathogenic missense changes in 263 people, making a total of 195 variants in 361 people **(Table 2).**

**Table 2:** Estimated population frequencies for predicted pathogenic variants in *TSC1* and *TSC2* in gnomAD v.2.1.1.

| **Gene** | **Pathogenic Structural variants** |  | **Pathogenic null variants** |  | **Predicted pathogenic missense variants (≤ 5 alleles)** |  | **Total predicted pathogenic variants** |  | **No. of predicted pathogenic variants in whole cohort** | **Population frequency in whole cohort** | **Population frequency in Control cohort (n=51,568)** |
|  | **No. of variants** | **No. of people** | **No. of variants** | **No. of people** | **No. of variants** | **No. of people** | **No. of variants** | **No. of people** |  |  |  |
|---|---|---|---|---|---|---|---|---|---|---|---|
| ***TSC1*** | None |  | 7 | 7 | 79 | 120 | 86 | 127 | 127 variants (n=119,031) | One in 937 | 48 variants in 62 people or One in 848 |
| ***TSC2*** | None |  | 20 | 91 | 89 | 143 | 109 | 234 | 234 variants (n=117,767) | One in 503 | 65 variants in 105 people or One in 483 |
| ***TSC1 and TSC2*** | None |  | 27 | 98 | 168 | 263 | 195 | 361 | 361 variants (n=119,031) | One in 330 | 113 variants in 167 people or One in 309 people |

### Population frequency using our strategy for the Control cohort

The population frequencies for predicted pathogenic variants in *TSC1* and *TSC2* in the Control subset of gnomAD v.2.1.1 were one in 309 people (corresponding to 167 affected people in 51,568), which was not different from the population frequency calculated in the overall cohort (Chi-squared = 0.429, p = 0.51) and confirmed that there was no potential bias from including people with tuberous sclerosis in the neurological or psychiatric gnomAD subgroups. **(Table 2)**.

### Assessment of our strategy for missense variants

We compared our strategy for identifying predicted pathogenic missense variants and those found pathogenic in LOVD. This demonstrated that, for *TSC1* missense changes, our strategy was relatively insensitive (50%) but highly specific (90%), with positive and negative predictive values of 83% and 64% respectively. Our strategy for *TSC2* variants was highly sensitive (90%) and specific (75%), with high positive (78%) and negative (88%) predictive values.

In addition, we used REVEL scores >0.80 and >0.932 where REVEL-positive variants were found in ≤ 5 alleles (for rarity) to assess the population frequencies for gnomAD v.2.1.1. For a REVEL score >0.932, the overall population frequency was one in 869 (one in 9,156 for *TSC1* and one in 950 for *TSC2*). For a REVEL score >0.80, the overall population frequency was one in 308 (one in 1,526 for *TSC1* and one in 381 for *TSC2*) **(Table 3)**.

**Table 3:** Estimating population frequencies for predicted pathogenic *TSC1* and *TSC2* variants in gnomAD v.2.1.1 using REVEL scores >0.932 or >0.80.

| Gene | Pathogenic Structural variants |  | Pathogenic null variants |  | Missense variants REVEL score<br>(≤ 5 alleles) |  | Total predicted pathogenic variants |  | No. of predicted pathogenic variants in whole cohort | Population frequency<br>in whole cohort |
|  | No. of variants | No. of people | No. of variants | No. of people | No. of variants | No. of people | No. of variants | No. of people |  |  |
|---|---|---|---|---|---|---|---|---|---|---|
| **REVEL> 0.932** |  |  |  |  |  |  |  |  |  |  |
| ***TSC1*** | None |  | 7 | 7 | 6 | 6 | 13 | 13 | 13 variants (n=119,031) | One in 9,156 |
| ***TSC2*** | None |  | 20 | 91 | 20 | 33 | 40 | 124 | 124 variants (n=117,767) | One in 950 |
| ***TSC1* and *TSC2*** | None |  | 27 | 98 | 26 | 39 | 53 | 137 | 137 variants (n=119,031) | One in 869 |
| **REVEL> 0.80** |  |  |  |  |  |  |  |  |  |  |
| ***TSC1*** | None |  | 7 | 7 | 49 | 71 | 56 | 78 | 78 variants (n=119,031) | One in 1,526 |
| ***TSC2*** | None |  | 20 | 91 | 132 | 218 | 152 | 309 | 309 variants (n=117,767) | One in 381 |
| ***TSC1* and *TSC2*** | None |  | 27 | 98 | 181 | 289 | 208 | 387 | 387 variants (n=119,031 ) | One in 308 |

**Table 4:**
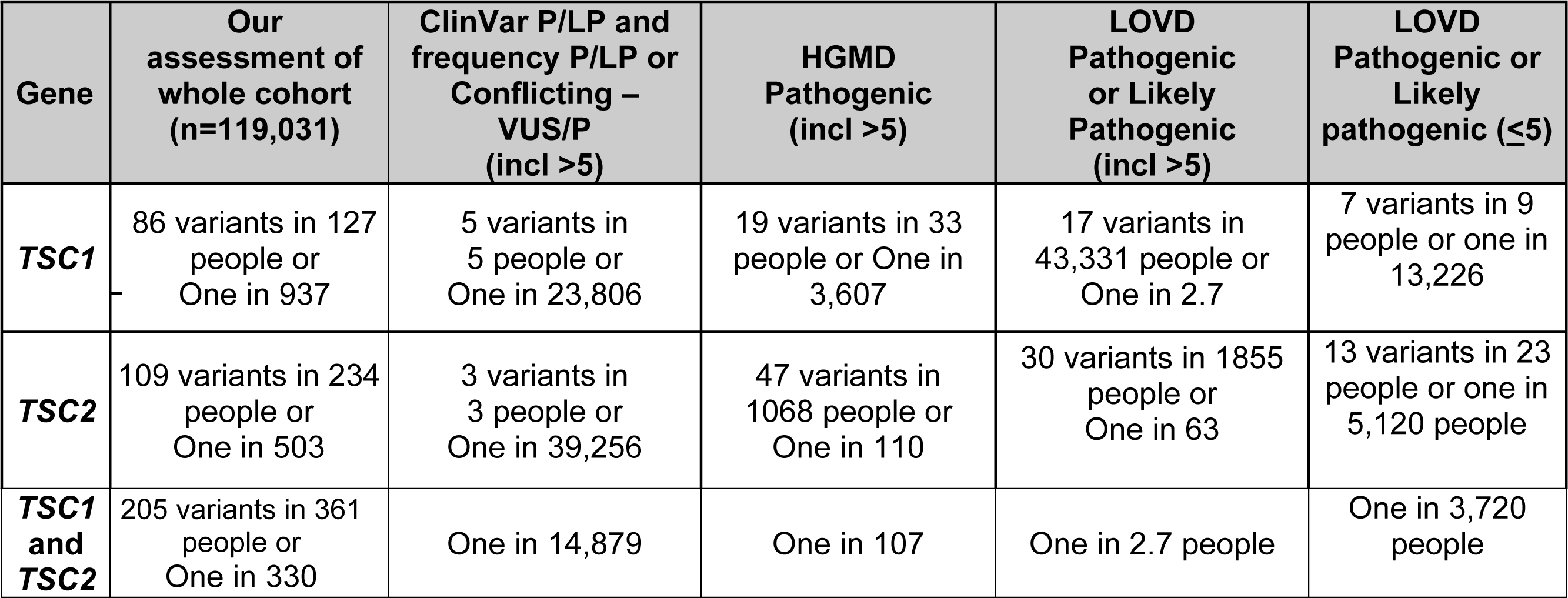
Estimated population frequencies of predicted pathogenic *TSC1* and *TSC2* variants in gnomAD v.2.1.1 using our strategy and variants also found in other datasets.

| **Gene** | **Our assessment of whole cohort<br>(n=119,031)** | **ClinVar P/LP and frequency P/LP or Conflicting – VUS/P<br>(incl >5)** | **HGMD Pathogenic<br>(incl >5)** | **LOVD Pathogenic or Likely Pathogenic<br>(incl >5)** | **LOVD Pathogenic or Likely pathogenic (≤5)** |
|---|---|---|---|---|---|
| ***TSC1*** | 86 variants in 127 people or<br>- One in 937 | 5 variants in 5 people or<br>One in 23,806 | 19 variants in 33 people or One in 3,607 | 17 variants in 43,331 people or<br>One in 2.7 | 7 variants in 9 people or one in 13,226 |
| ***TSC2*** | 109 variants in 234 people or<br>One in 503 | 3 variants in 3 people or<br>One in 39,256 | 47 variants in 1068 people or<br>One in 110 | 30 variants in 1855 people or<br>One in 63 | 13 variants in 23 people or one in 5,120 people |
| ***TSC1* and *TSC2*** | 205 variants in 361 people or<br>One in 330 | One in 14,879 | One in 107 | One in 2.7 people | One in 3,720 people |

### Population frequency of tuberous sclerosis using other databases

We then went on to compare our computationally-derived population frequencies with those calculated from the number of gnomAD variants assessed as disease-causing in the ClinVar, HGMD and LOVD databases. Initially, we included variants that were found in more than 5 alleles in gnomAD v.2.1.1, since reported variants were mainly from people with a clinical diagnosis of Tuberous sclerosis (HGMD, LOVD) and from accredited testing laboratories. However population frequencies for *TSC1* and *TSC2* were estimated to be one in 23,806 people for *TSC1,* one in 39,256 for *TSC2,* and overall one in 14,879 using ClinVar; one in 3,607 for *TSC1,* one in 110 for *TSC2,* and one in 107 overall using HGMD; and one in 2.7 for *TSC1,* one in

63 for *TSC,* and one in 2.7 overall using LOVD **(Table 3).** In summary, these population frequencies were very variable and sometimes too common to be realistic.

### Population frequencies using different strategies for tuberous sclerosis with the LOVD and ClinVar databases

The population frequencies for *TSC1* and *TSC2* were then estimated using ClinVar variants in gnomAD v.2.1.1 and v.4.1 after excluding structural and copy number variants because of the distortion from correcting for the smaller cohort. This demonstrated an overall population frequency of *TSC1* and *TSC2* of one in 14,879 in gnomAD v.2.1.1 and one in 9,552 in gnomAD v.4.1 **(Table 5).**

**Table 5:** Estimated population frequencies of predicted pathogenic *TSC1* and *TSC2* variants in gnomAD v.2.1.1 or gnomAD v.4.1 using LOVD, rare LOVD variants, or ClinVar datasets.

| **Strategy** | **gnomAD v.2.1.1** |  |  | **gnomAD v.4.1** |  |  |
|  | **Number of variants** | **Number of people** | **Population frequency (n=119,031)** | **Number of variants** | **Number of people** | **Population frequency (n=783,249)** |
|---|---|---|---|---|---|---|
| ***TSC1*** |  |  |  |  |  |  |
| **All P/LP in LOVD** | 17 | 43,331 | One in 2.7 | 37 | 228,973 | One in 3.4 |
| **All P/LP/Confl (VUS/P/LP) in ClinVar** | 5 | 5 | One in 23,806 | 20 | 46 | One in 17,027 |
| **P/LP/Confl (VUS/P/LP) in both ClinVar and P/LP in LOVD** | 1 | 1 | One in 119,031 | 14 | 35 | One in 22,379 |
| **P/LP in LOVD ≤ 5 in gnomAD v.2.1.1 or ≤ 30 in gnomAD v.4.1** | 7 | 9 | One in 13,226 | 27 | 116 | One in 6,752 |
| ***TSC2*** |  |  |  |  |  |  |
| **All P/LP in LOVD** | 30 | 1,855 | One in 63 | 58 | 8,322 | One in 94 |
| **All P/LP/Confl (VUS/P/LP) in ClinVar** | 3 | 3 | One in 39,256 | 24 | 36 | One in 21,757 |
| **P/LP/Confl (VUS/P/LP) in both ClinVar and P/LP in LOVD** | 0 | 0 | 0 | 3 | 4 | One in 195,812 |
| **P/LP in LOVD ≤ 5 in gnomAD v.2.1.1 or ≤ 30 in gnomAD v.4.1** | 13 | 23 | One in 5,120 | 44 | 277 | One in 2,827 |
| ***TSC1* plus *TSC2*** |  |  |  |  |  |  |
| **All P/LP in LOVD** | 47 | 45,186 | One in 2.7 | 95 | 237,295 | One in 3.3 |
| **All P/LP/Confl (VUS/P/LP) in ClinVar** | 8 | 8 | One in 14,879 | 44 | 82 | One in 9,552 |
| **P/LP/Confl (VUS/P/LP) in both ClinVar and P/LP in LOVD** | 1 | 1 | One in 119,031 | 17 | 39 | One in 20,083 |
| **P/LP in LOVD ≤ 5 in gnomAD v.2.1.1 or ≤ 30 in gnomAD v.4.1** | 20 | 32 | One in 3,720 | 71 | 393 | One in 1,993 |

The population frequency for tuberous sclerosis estimated for LOVD variants was overall one in 2.7 for gnomAD v.2.1.1 and one in 3.3 for gnomAD v.4.1.

The population frequency estimated using variants that were assessed as disease-causing in both ClinVar and LOVD was one in 119,031 for gnomAD v.2.1.1 and one in 20,083 for gnomAD v.4.1.

The LOVD database for *TSC1* and *TSC2* is curated by gene experts and so we decided to use gnomAD variants assessed disease-causing by LOVD but rare, occurring in ≤5 or ≤30 in gnomAD v.2.1.1 or v.4.1 respectively. These demonstrated an overall population frequency for tuberous sclerosis of one in 3,720 for gnomAD v.2.1.1 and one in 1,993 for gnomAD v.4.1 which were different from each other (OR 0.53, 95%CI 0.35 to 0.81, p=0.003) **(Table 6).**

**Table 6:** Number of gnomAD variants assessed as disease-causing LOVD also found in gnomADv.2.1.1 (≤5) or gnomAD v.4.1 (≤30).

| **Gene** | **Structural and Copy number variants** |  | **Null variants (Ter, frameshift and canonical splicing)** |  | **Missense variants** |  | **Total number of variants** |  | **No. of predicted pathogenic variants in whole cohort** | **Population frequency in whole cohort** |
|  | No. of variants | No. of people | No. of variants | No. of people | No. of variants | No. of people | No. of variants | No. of people |  |  |
|---|---|---|---|---|---|---|---|---|---|---|
| **gnomAD v.2.1.1** |  |  |  |  |  |  |  |  |  |  |
| ***TSC1*** | None |  | 0 | 0 | 7 | 9 | 7 | 9 | 9 variants in 119,031 people | One in 13,226 |
| ***TSC2*** | None |  | 0 | 0 | 13 | 23 | 13 | 23 | 23 variants in n=117,767 people | One in 5,120 |
| ***TSC1* and *TSC2*** | None |  | 0 | 0 | 20 | 32 | 20 | 32 | 32 variants in 119,031 people | One in 3,720 people |
| **gnomAD v.4.1** |  |  |  |  |  |  |  |  |  |  |
| ***TSC1*** | None |  | 15 | 36 | 12 | 80 | 27 | 116 | 116 variants in 770,104 people | One in 6,639 people |
| ***TSC2*** | None |  | 10 | 39 | 34 | 238 | 44 | 277 | 277 variants in n=783,249 people | One in 2,827 people |
| ***TSC1 and TSC2*** | None |  | 25 | 75 | 46 | 318 | 71 | 393 | 393 variants in 783,249 people | One in 1,993 |

We wondered then if the cut-off were too high for gnomAD v.4.1 and repeated the estimates for *TSC1* and *TSC2* with allele counts ≤5. These demonstrated 40 pathogenic variants in *TSC1* and 46 in *TSC2* corresponding to an overall population frequency of one in 9,108 for both *TSC1* and *TSC2*, and population frequencies of one 19,252 in for *TSC1* and one in 17,027 for *TSC2* for gnomAD v.4.1.

### Types of variants

Previous studies have found that null variants account for the majority of disease-causing variants in *TSC1,* and that *TSC2* is affected by both null and missense changes [15, 16]. Our study found missense variants were more common than null variants in both *TSC1* and *TSC2* in both gnomAD v.2.1.1 and v.4.1. No structural variants were present in gnomAD v.2.1.1 and no structural or copy number variants that were disease-causing in LOVD were found in gnomAD v.4.1.

## Discussion

The previously-reported population frequency for Tuberous sclerosis was at least one in 5,800 but only included people with known disease and not those who were undiagnosed with presumably milder manifestations. The present study found a wide range for the population frequency using computationally-predicted variants from gnomAD v.2.1.1 and v.4.1, or disease-causing variants from the ClinVar, HGMD or LOVD databases. However we concluded that, currently, the most accurate population frequency for tuberous sclerosis would be derived from variants that were rare and assessed as disease-causing in the LOVD *TSC1* and *TSC2* databases that are curated by gene experts. This population frequency was one in 3,720, with frequencies of one in 13,226 for *TSC1* variants and one in 5,120 for *TSC2*.

Missense changes accounted for the majority of predicted pathogenic variants in this ‘rare LOVD strategy’, which may reflect the relatively benign nature of disease in the gnomAD cohort since missense variants are often associated with milder features.

Conversely the low proportion of null variants in gnomAD assessed disease-causing by LOVD is consistent with few people with clinically-severe disease.

This study demonstrates some of the difficulties in assessing population frequencies with computational tools. Any population frequency derived from a database such as LOVD is still likely to be an underestimate because LOVD does not include pathogenicity assessments for all gnomAD variants. In addition, gnomAD does not include deep intronic splicing changes and only structural and copy number variants for subsets of the cohort. However our efforts to exclude frequently found variants (allele frequency ≤5) even those assessed disease-causing in LOVD may have excluded some pathogenic founder changes.

Using the same strategy for rare variants in gnomAD v.4.1 (disease-causing in LOVD and ≤ 30 alleles), the overall population frequency was one in 2,042, derived from one in 6,915 for *TSC1* and one in 2,897 for *TSC2* variants. This was more common than the estimate from gnomADv.2.1.1 probably because the higher allele cutoff of 30 alleles included more benign changes. When we repeated the calculation with a cutoff of 5, the overall population frequency was less common (one in 9,108) than the previously-reported one in 5,800. We rejected the results from gnomAD v.4.1 because of this uncertainty over the number of times a disease-causing variant might occur in gnomAD.

Interestingly, a previous computational study of tuberous sclerosis that included only null variants, found a frequency of one in 2,315 sclerosis using gnomAD v.2.1.1 [22]. Although this is more frequent than we found with the same version of LOVD, their method of assessment for pathogenicity was not apparent and their cut-off for rarity was higher than ours (0.01% versus 5 alleles or 0.004%).

The use of gnomAD has both strengths and limitations. gnomAD v.2.1.1 and v.4.1 are large datasets with little overlap, and are freely available and do not require ethics approval for their use. However gnomAD includes no clinical information so that variant pathogenicity cannot be confirmed. Indeed people with severe tuberous sclerosis may have been excluded from recruitment into the gnomAD cohorts.

Each of the strategies to identify predicted pathogenic variants similarly had strengths and limitations. Our computational approach had the advantage that it assessed each gnomAD variant. However the resulting population frequency of one in 330 was inconsistent with clinical observations, probably because of the high number of missense changes.

The ClinVar, HGMD and LOVD databases all include variants that have been assessed disease-causing by accredited laboratories using the ACMG/AMP criteria (ClinVar) or that have been reported in people with suspected tuberous sclerosis in the medical literature or by laboratories (HGMD, LOVD). However these databases do not include assessments for all gnomAD variants, and thus, underestimate the population frequency. ClinVar is more recently established, includes fewer pathogenic variants than HGMD and LOVD, and resulted in a population frequency that was much less than previously reported. On the other hand, both HGMD and LOVD also include variants reported before the publication of the ACMG/AMP criteria and the availability of datasets (ExAC, gnomAD) for assessing rarity, both of which factors predispose to errors. The LOVD database is curated by gene experts but still includes some variants that were very common in gnomAD so that our final analysis used LOVD-assessed disease-causing variants present in ≤ 5 alleles in gnomAD v.2.1.1. The uncertainty over the limit for the allele number for a suspected disease-causing variant in gnomAD v.4.1 meant that we did not accept the corresponding population frequency.

The LOVD analysis found variants in *TSC2* occurred at least twice as often as for *TSC1* in both versions of gnomAD which was consistent with previous reports [5]. Pathogenic variants in the LOVD website found frameshift variants were more common in *TSC1* and missense variants were more common in *TSC2,* but the LOVD analysis of gnomAD identified more missense changes for both *TSC1* and *TSC2*.

This is likely because missense variants are associated with milder disease and possibly because of the difficulty in assessing missense variants for pathogenicity. There is no evidence that missense variants contribute to the isolated renal angiolipoma that occur in up to 3% of the normal population and which are currently attributed to mainly somatic variants.

This study found Tuberous sclerosis in at least one in 3,720 of the population. It suggested that predicted pathogenic variants in *TSC1* and *TSC2* are more common than previously reported and that people with missense variants associated with a milder phenotype occur undetected within the community. The number of people with tuberous sclerosis though will depend on the penetrance of the pathogenic variants, which varies even in members of the same family [37]. The strengths of this study were the use of two large minimally-overlapping gnomAD databases, and testing different strategies for an optimal approach. The study’s major weakness was the lack of clinical data in gnomAD to confirm the population frequency. Future studies will further refine these results but the use of large datasets will still be limited by the difficulty in interpreting missense variants, the lack of imaging to confirm the suspected diagnosis of tuberous sclerosis, and incomplete penetrance of the disease.

## Acknowledgments

We would like to thank the developers of gnomAD, ClinVar, LOVD, and HGMD, for the use of their databases and the people who contributed their data. We would also like to thank the developers of the in-silico tools (PP2, SIFT, Mutation Taster, Clustal Omega) for making their tools available.

## Author contributions

SV undertook the bioinformatic analysis and drafted the manuscript; MH supervised the bioinformatic analysis; and JS initiated the project, supervised it and modified the final manuscript draft.

## Data availability statement

All data reported here is either available in this manuscript or available from the authors on reasonable request.

## Conflicts of Interest to declare

The authors have no financial Conflicts of Interest to declare.

## Notes

### Competing Interest Statement

The authors have declared no competing interest.

